# Association of PREview Scores With Medical School Progression and 4-Year Graduation

**DOI:** 10.64898/2026.12.30.26371773

**Authors:** Kenneth Royal, Andrea Carpentieri, David Stenulson, Robert Santos

**Affiliations:** Association of American Medical Colleges

**Keywords:** Medical education, Situational judgment test, Medical school admissions, Educational measurement, Outcomes assessment

## Abstract

**Purpose:** To examine whether PREview scores were associated with on-time medical school progression and 4-year graduation after accounting for Medical College Admission Test scores, undergraduate grade point average, and other covariates.

**Method:** The authors conducted a retrospective cohort study of students with PREview scores who entered traditional US MD programs from 2021 through 2025, with follow-up through August 31, 2026. For each outcome, they fit multilevel logistic regression models with school-specific random intercepts and adjusted for Medical College Admission Test scores, undergraduate grade point average, demographic characteristics, and matriculation cohort.

**Results:** The cohort included 39,277 students at 160 medical schools. On-time rates were 97.1% (38,087/39,212) for second-year progression, 93.2% (25,893/27,775) for third-year progression, 85.1% (14,156/16,638) for fourth-year progression, and 79.8% (6,114/7,660) for 4-year graduation. The corresponding adjusted odds ratios per 1-point increase in PREview score were 1.035 (95% confidence interval, 0.999–1.072), 1.040 (1.011–1.069), 1.029 (1.004–1.055), and 1.047 (1.013–1.082).

**Conclusions:** Higher PREview scores were associated with modestly higher estimated odds of on-time medical school progression and 4-year graduation after adjustment for academic admissions measures and other covariates.

## Introduction

Medical school admissions committees seek applicants with both the academic preparation necessary for medical school and the personal and professional attributes required for effective clinical practice.^1,2^ Academic indicators such as Medical College Admission Test® (MCAT®) scores and undergraduate grade point average (uGPA) are established predictors of educational performance.^3,4^ However, they do not capture the full range of competencies relevant to medical education and clinical practice. Increasing emphasis on professionalism, teamwork, ethical decision making, and interpersonal effectiveness has therefore prompted greater attention to admissions assessments beyond traditional academic achievement.^1^

The Association of American Medical Colleges (AAMC) PREview® professional readiness examination was developed to assess such competencies. PREview® is a situational judgment test that evaluates applicants’ understanding of effective and ineffective responses to situations they may encounter in medical education, healthcare, and other contexts. The examination assesses applicants’ judgment about the effectiveness of behaviors in situations involving competencies related to ethics, teamwork, reliability, resilience and adaptability, interpersonal effectiveness, and understanding others.^2,5^ Because these competencies are not the primary constructs assessed by traditional academic indicators, an important question is whether PREview scores provide information that is nonredundant with MCAT scores and uGPA and contributes to the prediction of educational outcomes beyond these established measures.^6^ Evidence of nonredundancy and incremental prediction would support interpreting academic and professional readiness measures as complementary sources of information about applicant readiness.

Medical school progression and graduation are particularly important outcomes for evaluating this contribution.^7,8^ Delayed progression, extended time to degree, and attrition can have considerable consequences for students, medical schools, and the physician workforce.⁹˒¹⁰ Timely progression and graduation have therefore served as consequential outcomes in validity research examining medical school admissions measures.^4,11,12^

The relevance of professional readiness at entry to educational outcomes may extend across the continuum of undergraduate medical education (UME). During the pre-clinical years, success requires the acquisition and application of biomedical knowledge and performance on academically oriented assessments, domains for which MCAT scores and uGPA are established predictors.^4^ As students enter clinical education, they increasingly encounter complex workplace environments requiring teamwork, professionalism, adaptability, and interpersonal judgment. PREview® is intended to assess applicants’ readiness at entry to exercise judgment in situations involving such competencies, rather than the fully developed professional capabilities expected later in training. Readiness at entry may therefore be associated with educational outcomes across multiple stages as these capabilities are further developed through medical education. Examining longitudinal milestones across the UME continuum provides an opportunity to evaluate whether PREview scores contribute predictive information at different stages beyond traditional academic indicators.

An emerging body of research has examined relationships between PREview scores, other admissions measures, and subsequent outcomes. PREview scores demonstrate modest correlations with MCAT scores, uGPA, and interview ratings, indicating that PREview scores provide information not fully reflected in these other admissions measures.^6^ Recent research has also examined PREview scores in relation to admissions outcomes and post-interview evaluations.^13^ Early longitudinal research further demonstrated associations with faculty ratings of professional behaviors and incremental prediction of several professional competency ratings beyond MCAT scores and uGPA.^14^ National studies have extended this evidence to non-academic termination and contemporaneous professionalism concerns^12,15^. Collectively, these findings support a multidimensional view of readiness in which academic and professional measures provide complementary rather than redundant information. Whether PREview scores provide incremental prediction of longitudinal medical school progression and graduation beyond established academic measures is unknown.

The present study examined the incremental validity of PREview scores for medical school progression and graduation among US medical students. Using a large national cohort and adjusting for MCAT scores, uGPA, demographic characteristics, matriculation cohort, and institutional effects, we evaluated associations with on-time attainment of key milestones and graduation. We also examined overlap between PREview scores and traditional academic indicators. We hypothesized that PREview scores would provide predictive information for medical school progression and graduation beyond MCAT scores and uGPA.

## Method

### Study Design and Participants

This retrospective cohort study used linked, deidentified AAMC application, assessment, and educational records. PREview® and Medical College Admission Test® (MCAT®) scores were obtained from AAMC assessment records. Undergraduate grade point average (uGPA) and demographic characteristics were obtained from the American Medical College Application Service (AMCAS®). During application verification, AMCAS converts transcript grades according to standardized grade-conversion procedures and calculates a cumulative undergraduate GPA that includes undergraduate postbaccalaureate coursework but excludes graduate coursework. Educational outcomes were derived from enrollment, program status, progression, and graduation information reported by medical schools to the AAMC Student Records System (SRS®). Records were available from the AAMC Data Warehouse through August 31, 2026.

The study included students matriculating into US MD programs from 2021 through 2025 who began training in traditional MD pathways. For each outcome, eligibility was limited to students who remained in the traditional MD pathway through the relevant outcome assessment. Students who transitioned to joint-degree or other alternative program pathways, or otherwise experienced program or enrollment-status changes that altered the expected progression timeline, were excluded from that outcome-specific analysis. Analytic samples therefore varied according to outcome eligibility and available follow-up.

### Variables

The primary predictor was PREview score, which ranges from 1 to 9. Scores were modeled continuously, with the estimated association representing the change in outcome odds associated with a 1-point increase in PREview score.

Primary outcomes were on-time progression to the second (M2), third (M3), and fourth (M4) years of medical school and graduation within four years. On-time progression was defined according to the expected progression timeline for students in traditional MD programs. Outcomes were determined from registrar-reported enrollment, progression, program status, and graduation records available through August 31, 2026.

Covariates were age at matriculation, gender, underrepresented-in-medicine (URIM) status, parental educational attainment, and matriculation year.

### Data Analysis

Incremental validity was evaluated using multilevel logistic regression models with institution-specific random intercepts to account for clustering of students within medical schools. For each outcome, a base model included MCAT score, uGPA, age at matriculation, gender, URIM status, parental educational attainment, and matriculation cohort. PREview score was then added to determine whether it contributed predictive information beyond these established measures and covariates. Improvement in model fit after adding PREview score was assessed using likelihood-ratio (LR) tests. Associations are reported as odds ratios (ORs), 95% CIs, and 2-sided Wald *P* values.

Relationships among admissions measures were examined to determine the extent to which PREview scores overlapped with traditional academic readiness indicators. Pearson correlations quantified pairwise relationships among PREview scores, MCAT scores, and uGPA. A linear regression model additionally estimated the proportion of PREview score variance jointly accounted for by MCAT score and uGPA.

Sensitivity analyses used institution fixed-effects models to provide stronger control for differences among medical schools. Primary analyses were repeated after excluding the 2021 matriculation cohort, which represented the earliest phase of PREview® implementation. Progression analyses were also repeated after excluding the most recent cohort available for each outcome to determine whether shorter follow-up among newer cohorts influenced the findings. Restricted cubic splines were used to determine whether the association with PREview score differed across the score range rather than following the linear relationship assumed in the primary models.

Complete-case analysis was used without imputation. Primary analyses included 39,212 students from 159 schools for M2 progression, 27,775 from 157 schools for M3 progression, 16,638 from 156 schools for M4 progression, and 7,660 from 154 schools for 4-year graduation.

All tests were 2-sided, and *P* < .05 was considered statistically significant. Because the 4 outcomes represented prespecified educational milestones and interpretation emphasized effect estimates and CIs rather than isolated hypothesis tests, no multiplicity adjustment was applied to the primary analyses. As a sensitivity analysis, *P* values for the 4 primary PREview associations were adjusted using Bonferroni, Holm, and Benjamini-Hochberg procedures. Analyses were conducted using Stata version 18 (StataCorp LLC).

### Research Ethics

Students consented to research use of their AMCAS®, MCAT®, PREview®, and educational records through established AAMC processes. The American Institutes for Research Institutional Review Board determined the study exempt from human subjects review (protocol EX00701).

## Results

### Study Sample

The study cohort included all eligible students with PREview scores who matriculated into traditional MD programs during the 2021 through 2025 matriculation cohorts. The cohort comprised 39,277 students from 160 MD-granting medical schools. Mean (SD) age at matriculation was 24.2 (2.5) years, mean MCAT score was 512.1 (6.4), mean uGPA was 3.77 (0.23), and mean PREview score was 5.72 (1.87). Women comprised 58.1% of the sample, and 22.2% were classified as URIM.

Outcome-specific eligibility and available follow-up determined the analytic samples. The M2 progression analysis included 39,212 students from 159 schools, the M3 progression analysis included 27,775 students from 157 schools, the M4 progression analysis included 16,638 students from 156 schools, and the 4-year graduation analysis included 7,660 students from 154 schools. On-time progression or graduation occurred among 38,087 students (97.1%) for M2, 25,893 (93.2%) for M3, 14,156 (85.1%) for M4, and 6,114 (79.8%) for 4-year graduation (Table 1).

**Table 1.**
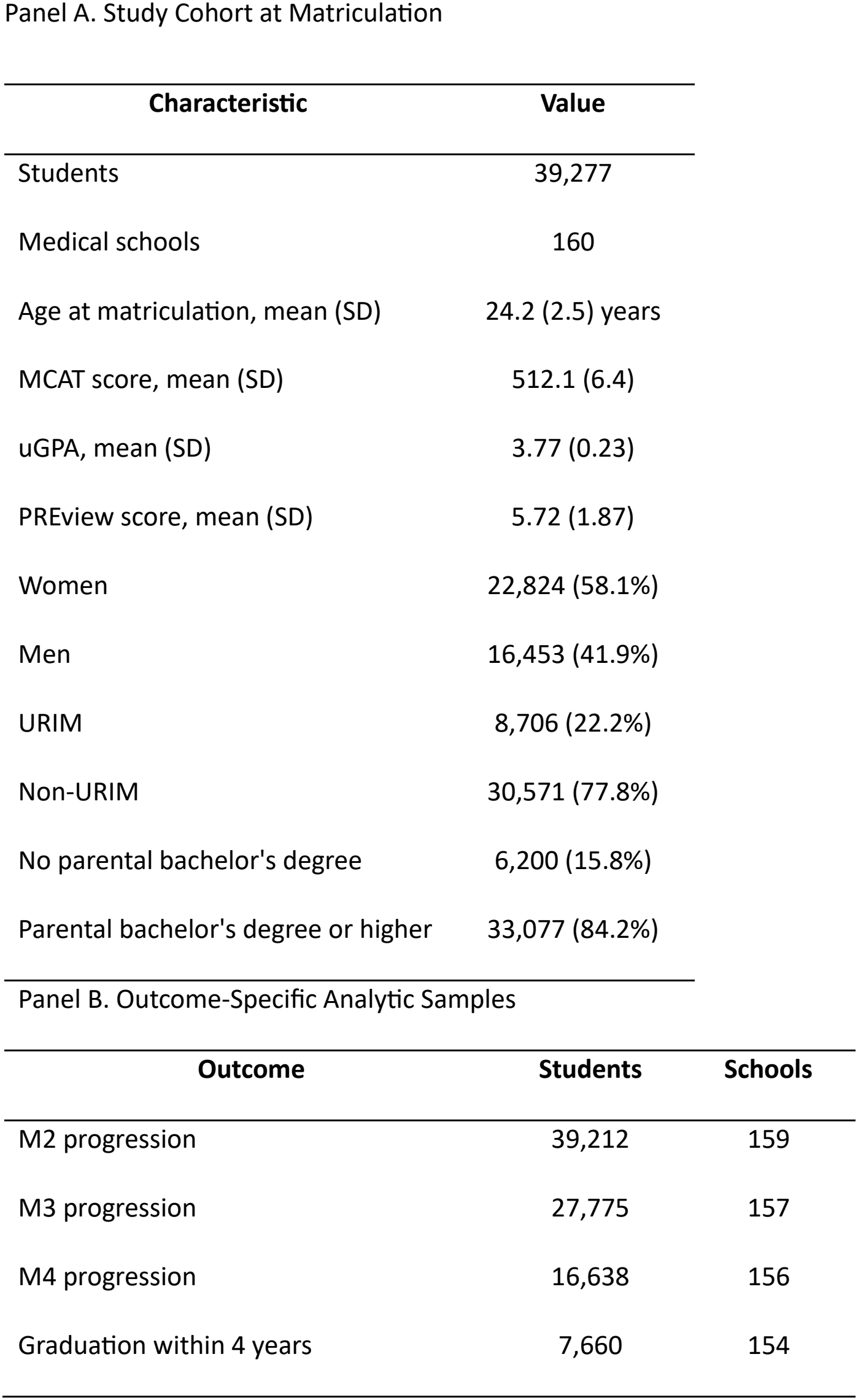
Study Cohort and Analytic Sample Characteristics.

| Panel A. Study Cohort at Matriculation |  |  |
| **Characteristic** | **Value** |  |
|---|---|---|
| Students | 39,277 |  |
| Medical schools | 160 |  |
| Age at matriculation, mean (SD) | 24.2 (2.5) years |  |
| MCAT score, mean (SD) | 512.1 (6.4) |  |
| uGPA, mean (SD) | 3.77 (0.23) |  |
| PREview score, mean (SD) | 5.72 (1.87) |  |
| Women | 22,824 (58.1%) |  |
| Men | 16,453 (41.9%) |  |
| URIM | 8,706 (22.2%) |  |
| Non-URIM | 30,571 (77.8%) |  |
| No parental bachelor's degree | 6,200 (15.8%) |  |
| Parental bachelor's degree or higher | 33,077 (84.2%) |  |
| Panel B. Outcome-Specific Analytic Samples |  |  |
| **Outcome** | **Students** | **Schools** |
| M2 progression | 39,212 | 159 |
| M3 progression | 27,775 | 157 |
| M4 progression | 16,638 | 156 |
| Graduation within 4 years | 7,660 | 154 |

### Relationships Among Admissions Measures

PREview scores correlated modestly with MCAT scores (*r* = 0.237) and uGPA (*r* = 0.158); the correlation between MCAT scores and uGPA was *r* = 0.328 (Table 2). Together, MCAT scores and uGPA accounted for 6.3% of the variance in PREview scores (R² = 0.063).

**Table 2.** Correlations Among Admissions Measures.

| **Variable** | **PREview** | **MCAT** | **uGPA** |
|---|---|---|---|
| PREview | 1.000 | 0.237 | 0.158 |
| MCAT | 0.237 | 1.000 | 0.328 |
| uGPA | 0.158 | 0.328 | 1.000 |

Note: Correlations were calculated among 39,277 students.

### Incremental Validity of PREview Scores

After adjustment for MCAT score, uGPA, demographic characteristics, matriculation cohort, and institutional clustering, PREview scores were positively associated with M3 progression (OR, 1.040; 95% CI, 1.011-1.069; *P* = .006), M4 progression (OR, 1.029; 95% CI, 1.004-1.055; *P* = .025), and graduation within four years (OR, 1.047; 95% CI, 1.013-1.082; *P* = .006). In the primary model, the association with M2 progression did not reach statistical significance (OR, 1.035; 95% CI, 0.999-1.072; *P* = .060) (Table 3; Table S1 in Supplemental Digital Appendix 1).

**Table 3.**
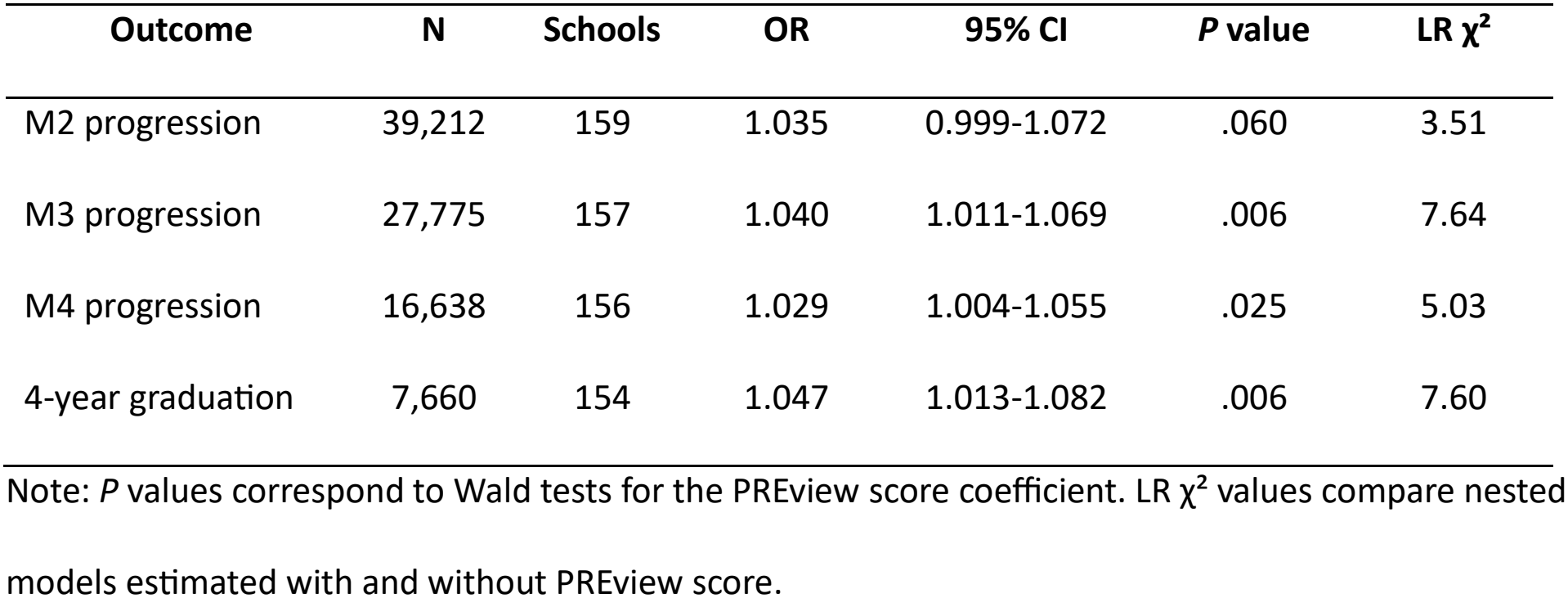
Incremental Validity of PREview Scores in Adjusted Multilevel Models.

| **Outcome** | **N** | **Schools** | **OR** | **95% CI** | ***P* value** | **LR χ<sup>2</sup>** |
|---|---|---|---|---|---|---|
| M2 progression | 39,212 | 159 | 1.035 | 0.999-1.072 | .060 | 3.51 |
| M3 progression | 27,775 | 157 | 1.040 | 1.011-1.069 | .006 | 7.64 |
| M4 progression | 16,638 | 156 | 1.029 | 1.004-1.055 | .025 | 5.03 |
| 4-year graduation | 7,660 | 154 | 1.047 | 1.013-1.082 | .006 | 7.60 |

Note: *P* values correspond to Wald tests for the PREview score coefficient. LR χ<sup>2</sup> values compare nested models estimated with and without PREview score.

In the primary analyses, LR tests comparing models with and without PREview score indicated improved model fit for M3 progression (LR χ² = 7.64; *P* = .006), M4 progression (LR χ² = 5.03; *P* = .025), and 4-year graduation (LR χ² = 7.60; *P* = .006), but not M2 progression (LR χ² = 3.51; *P* = .061).

### Sensitivity and Robustness Analyses

Institution fixed-effects models produced estimates highly similar to the primary multilevel models (Table 4). PREview scores were associated with M3 progression (OR, 1.041; 95% CI, 1.012-1.070; *P* = .005), M4 progression (OR, 1.031; 95% CI, 1.005-1.057; *P* = .020), and 4-year graduation (OR, 1.051; 95% CI, 1.017-1.087; *P* = .003), whereas the M2 association remained nonsignificant (OR, 1.034; 95% CI, 0.998-1.072; *P* = .065).

**Table 4.** Comparison of Multilevel and Institution Fixed-Effects Models.

| **Outcome** | **Random OR (95% CI)** | ***P* Value** | **Fixed OR (95% CI)** | ***P* Value** |
|---|---|---|---|---|
| M2 progression | 1.035 (0.999-1.072) | .060 | 1.034 (0.998-1.072) | .065 |
| M3 progression | 1.040 (1.011-1.069) | .006 | 1.041 (1.012-1.070) | .005 |
| M4 progression | 1.029 (1.004-1.055) | .025 | 1.031 (1.005-1.057) | .020 |
| 4-year graduation | 1.047 (1.013-1.082) | .006 | 1.051 (1.017-1.087) | .003 |

After exclusion of the 2021 matriculation cohort, estimated associations with PREview scores remained similar to those in the primary analyses (Table 5). Each 1-point increase in PREview score was associated with higher odds of M2 progression (OR, 1.039; 95% CI, 1.001-1.079; *P* = .042), M3 progression (OR, 1.040; 95% CI, 1.010-1.071; *P* = .009), M4 progression (OR, 1.032; 95% CI, 1.004-1.061; *P* = .027), and 4-year graduation (OR, 1.066; 95% CI, 1.023-1.110; *P* = .002).

**Table 5.** Sensitivity Analysis Excluding the 2021 Cohort (Random-Effects Models)

| **Outcome** | **Primary N** | **Primary OR (95% CI)** | ***P* Value** | **Excluding 2021 N** | **OR (95% CI)** | ***P* Value** |
|---|---|---|---|---|---|---|
| M2 progression | 39,212 | 1.035 (0.999-1.072) | .060 | 36,454 | 1.039 (1.001-1.079) | .042 |
| M3 progression | 27,775 | 1.040 (1.011-1.069) | .006 | 25,017 | 1.040 (1.010-1.071) | .009 |
| M4 progression | 16,638 | 1.029 (1.004-1.055) | .025 | 13,882 | 1.032 (1.004-1.061) | .027 |
| 4-yr graduation | 7,660 | 1.047 (1.013-1.082) | .006 | 4,904 | 1.066 (1.023-1.110) | .002 |

Estimated associations with PREview scores remained similar when progression analyses were restricted to earlier matriculation cohorts with longer follow-up. The corresponding ORs were 1.034 (95% CI, 0.991-1.079) for M2 progression, 1.036 (95% CI, 1.000-1.073) for M3 progression, and 1.039 (95% CI, 1.003-1.077) for M4 progression (Table S2 in Supplemental Digital Appendix 1). Restricted cubic spline analyses showed no statistically significant evidence of departure from linearity for any primary outcome (all *P* ≥ .055; Table S3 in Supplemental Digital Appendix 1).

Multiplicity-adjusted analyses yielded similar conclusions. Associations with M3 progression and 4-year graduation remained statistically significant using Bonferroni, Holm, and Benjamini-Hochberg procedures; the M4 association remained significant using Holm and Benjamini-Hochberg adjustments but not Bonferroni adjustment, whereas the M2 association remained nonsignificant under all three procedures (Table S4 in Supplemental Digital Appendix 1).

## Discussion

This national study included US MD matriculants with PREview scores from 160 medical schools across the 2021 through 2025 matriculation cohorts. PREview scores provided incremental predictive information for M3 progression, M4 progression, and 4-year graduation beyond MCAT scores and uGPA after accounting for demographic characteristics, matriculation cohort, and institutional effects. Each 1-point increase in PREview score was associated with 4.0% higher odds of M3 progression, 2.9% higher odds of M4 progression, and 4.7% higher odds of graduation within four years. The corresponding 3.5% increase in the odds of M2 progression did not reach statistical significance in the primary analysis. Estimates were highly similar across alternative approaches to controlling for institutional differences and remained stable when progression analyses were restricted to earlier matriculation cohorts with longer follow-up.

This is the first national study to examine the incremental validity of PREview scores for progression through multiple educational milestones and graduation across US medical schools. The findings extend an accumulating body of PREview validity evidence spanning professional competency ratings, applicant professionalism indicators and non-academic termination.^12,14,15^ Whereas these prior studies established relationships with specific professional, behavioral, and educational outcomes, the present study extends the criterion domain to standardized longitudinal milestones reflecting successful advancement through medical education. Progression and graduation have long served as important benchmarks in national validity studies of medical school admissions measures,^4,11^ and the present findings demonstrate that PREview scores contribute predictive information for these consequential outcomes beyond established academic indicators.

PREview scores provided information that was largely nonredundant with traditional academic admissions measures. MCAT scores and uGPA jointly accounted for only 6.3% of the variance in PREview scores, indicating that most variation in PREview scores was not explained by these academic measures. This pattern is consistent with prior modest relationships between PREview scores and other admissions measures, including interview ratings.^6^ Nonredundancy alone, however, does not establish incremental validity; an additional measure must also contribute predictive information beyond existing measures for relevant outcomes. PREview scores remained associated with M3 progression, M4 progression, and 4-year graduation after adjustment for MCAT scores, uGPA, and other covariates. Together, these findings indicate that PREview scores contribute predictive information that is complementary to, rather than redundant with, traditional academic readiness measures.

The magnitude of the PREview association was modest and broadly similar across progression milestones, and the study was not designed to test whether associations differed significantly across stages of training. The competencies assessed by PREview® could nevertheless plausibly contribute differently across stages of medical education as students encounter changing academic, interpersonal, and workplace-based demands. This possibility warrants further study, but the present findings do not show that PREview score associations become stronger at later stages of training.

The findings were robust across alternative analytic approaches. Institution fixed-effects models produced estimates closely approximating those from the primary multilevel models, suggesting that the observed associations were not readily explained by stable differences among participating medical schools. Exclusion of the 2021 matriculation cohort likewise produced similar estimates for M2, M3, and M4 progression and a somewhat larger estimate for 4-year graduation, indicating that the findings were not dependent on the earliest phase of PREview® implementation. Progression estimates were similar in analyses restricted to earlier matriculation cohorts with longer follow-up. Restricted cubic spline analyses provided no statistically significant evidence of departure from linearity for any primary outcome (all *P* ≥ .055) and therefore did not provide evidence against the continuous specification used in the primary models.

Among the primary outcomes, the largest estimated association with PREview score was observed for graduation within four years. Graduation represents a distal educational outcome reflecting successful advancement through academic, clinical, and professional phases of UME. Graduation and timely progression also have implications for physician workforce development because delays in training may postpone entry into residency and, ultimately, independent clinical practice.^16^ Each 1-point increase in PREview score was associated with 4.7% higher odds of graduating within four years after adjustment for MCAT score, uGPA, demographic characteristics, matriculation cohort, and institutional effects. Although modest in magnitude, this association provides evidence that PREview scores contribute information about a consequential longitudinal educational outcome beyond established academic admissions measures.

## Limitations

Several limitations should be considered. First, the observational design does not allow causal conclusions. Second, analyses were limited to matriculated students with PREview scores, and range restriction in this selected population may attenuate observed associations. Because analyses were conditional on matriculation, selection into medical school, including possible use of PREview scores in admissions decisions at participating institutions, may also have influenced observed score distributions and associations with subsequent outcomes. Although the study included matriculants from a broad range of US MD programs, the findings may not generalize to applicants who did not matriculate or to medical education settings and admissions contexts not represented in this study.

Third, progression and graduation represent only a subset of meaningful admissions validity outcomes. Future research should examine clinical performance, professionalism, licensure, residency performance, and other downstream outcomes. Finally, follow-up differed across matriculation cohorts and educational milestones. Estimated associations with PREview scores were similar in analyses restricted to earlier matriculation cohorts with longer follow-up. Additional follow-up will allow further evaluation of longer-term outcomes and the stability of associations across stages of medical education.

## Conclusions

PREview scores demonstrated modest incremental associations with medical school progression and graduation beyond MCAT scores and uGPA after accounting for demographic characteristics, matriculation cohort, and institutional effects. PREview scores also provided information that was largely nonredundant with traditional academic readiness measures. Together, these findings extend the validity evidence for PREview by demonstrating that this additional information is associated with highly consequential longitudinal educational outcomes.

## Data Availability

The datasets generated or analyzed during this study are not publicly available because they are derived from restricted AAMC data sources that cannot be publicly shared. Requests for access to de-identified data may be considered on a case-by-case basis, subject to approval by the AAMC. Requests to access the datasets should be directed to Dr. Kenneth Royal.

## Acknowledgements

The authors thank the following AAMC personnel for reviewing earlier drafts of the manuscript: Jessie Hyland, Cynthia Searcy, Javarro Russell, and Gabrielle Campbell. The authors also thank the following AAMC personnel for their administrative contributions to the study: Jerrod White and Brianna Gunter.

## References

1. Patterson F, Knight A, Dowell J, Nicholson S, Cousans F, Cleland J. How effective are selection methods in medical education? A systematic review. Med Educ. 2016;50(1):36–60. doi:10.1111/medu.12817

2. Association of American Medical Colleges. A framework for professional readiness. Accessed September 15, 2026. https://students-residents.aamc.org/aamc-preview/framework-professional-readiness

3. Donnon T, Paolucci EO, Violato C. The predictive validity of the MCAT for medical school performance and medical board licensing examinations: a meta-analysis of the published research. Acad Med. 2007;82(1):100-106. doi:10.1097/01.ACM.0000249878.25186.b7

4. Hanson JT, Busche K, Elks ML, et al. The validity of MCAT scores in predicting students’ performance and progress in medical school: results from a multisite study. Acad Med. 2022;97(9):1374–1384. doi:10.1097/ACM.0000000000004754

5. Berardi-Demo L, Cunningham T, Dunleavy DM, McClure SC, Richards BF, Terregino CA. Designing a situational judgment test for use in medical school admissions. Acad Med. 2024;99(2):134–138. doi:10.1097/ACM.0000000000005471

6. Ellison HB, Grabowski CJ, Schmude M, et al. Evaluating a situational judgment test for use in medical school admissions: two years of AAMC PREview exam administration data. Acad Med. 2024;99(2):183–191. doi:10.1097/ACM.0000000000005548

7. Nguyen M, Song SH, Ferritto A, Ata A, Mason HRC. Demographic factors and academic outcomes associated with taking a leave of absence from medical school. JAMA Netw Open. 2021;4(1):e2033570. doi:10.1001/jamanetworkopen.2020.33570

8. Eidtson WH, Nguyen M, Hodgens TM, et al. Compounded challenges: the impact of race and disability on leave of absence and time to graduation during undergraduate medical education. Acad Med. 2025;100(10S suppl 1):S105-S112. doi:10.1097/ACM.0000000000006125

9. Maher BM, Hynes H, Sweeney C, et al. Medical school attrition-beyond the statistics: a ten year retrospective study. BMC Med Educ. 2013;13:13. doi:10.1186/1472-6920-13-13

10. Rawlinson EC. Factors affecting medical student attrition: a review of literature from the decade before COVID-19. Electron J Med Educ Technol. 2025;18(1):em2501. doi:10.29333/ejmets/15904

11. Dunleavy DM, Kroopnick MH, Dowd KW, Searcy CA, Zhao X. The predictive validity of the MCAT exam in relation to academic performance through medical school: a national cohort study of 2001-2004 matriculants. Acad Med. 2013;88(5):666–671. doi:10.1097/ACM.0b013e3182864299

12. Royal KD, Carpentieri A, Santos R, Stenulson D. Predictors of academic and non-academic termination from medical schools. Cureus. 2025;17(12):e98889. doi:10.7759/cureus.98889

13. Catlett JL II, Sarfo EK, Maysonet J, Parkas V, Swartz TH. Validity and equity of the AAMC PREview situational judgment test in U.S. medical school admissions. Med Teach. 2026;48(8):1384–1392. doi:10.1080/0142159X.2026.2621963

14. Ballejos MP, Cestone C, Copeland HL, Dunleavy DM, Geiger T, Patel D. Predicting medical student performance with a situational judgment test in admissions. Acad Med. 2024;99(2):175–182. doi:10.1097/ACM.0000000000005516

15. Royal KD, Carpentieri AM, Santos R, Stenulson DW. PREview scores and applicant conduct indicators: distinguishing current professional readiness from historical events. Front Med (Lausanne). 2026;13:1884967. doi:10.3389/fmed.2026.1884967

16. Nguyen M, Mason HRC, Russell R, et al. Leave of absence and medical student placement into graduate medical education by race and ethnicity. JAMA. 2024;331(18):1588–1590. doi:10.1001/jama.2024.4797

