## Supplemental Tables for "Association of PREview Scores With Medical School Progression and 4-Year Graduation"

### Supplemental Digital Appendix 1. Additional Analyses


Table S1. Fully Adjusted Multilevel Logistic Regression Models for On-Time Medical School Progression and 4-Year Graduation

Table S2. Sensitivity Analysis Restricted to Earlier Matriculation Cohorts With Longer Follow-up

Table S3. Restricted Cubic Spline Sensitivity Analysis for PREview Score

Table S4. Multiplicity Sensitivity Analysis for Primary Outcomes

**Table S1. Fully Adjusted Multilevel Logistic Regression Models for On-Time Medical School Progression and 4-Year Graduation**

| Predictor | M2 Progression OR (95% CI) | *P* Value | M3 Progression OR (95% CI) | *P* Value | M4 Progression OR (95% CI) | *P* Value | 4-Year Graduation OR (95% CI) | *P* Value |
| --- | --- | --- | --- | --- | --- | --- | --- | --- |
| PREview score | 1.035 (0.999-1.072) | .060 | 1.040 (1.011-1.069) | .006 | 1.029 (1.004-1.055) | .025 | 1.047 (1.013-1.082) | .006 |
| MCAT score | 1.078 (1.065-1.093) | <.001 | 1.075 (1.063-1.086) | <.001 | 1.054 (1.044-1.065) | <.001 | 1.041 (1.028-1.055) | <.001 |
| Undergraduate GPA | 1.979 (1.494-2.623) | <.001 | 1.837 (1.476-2.287) | <.001 | 1.767 (1.430-2.183) | <.001 | 1.825 (1.398-2.383) | <.001 |
| N | 39,212 | | 27,775 | | 16,638 | | 7,660 | |
| Medical schools | 159 | | 157 | | 156 | | 154 | |

**Note:** ORs and 95% CIs are from multilevel logistic regression models with institution-specific random intercepts. Each model included PREview score, MCAT score, undergraduate GPA, age at matriculation, gender, URIM status, parental educational attainment, and matriculation cohort. Continuous predictors were modeled in their original units; ORs therefore represent the estimated change in outcome odds associated with a 1-point increase in PREview score, a 1-point increase in MCAT score, or a 1-unit increase in undergraduate GPA. Estimates for adjustment covariates and matriculation cohort are not displayed.

**Table S2. Sensitivity Analysis Restricted to Earlier Matriculation Cohorts With Longer Follow-up**

| Outcome | Cohorts Included | N | Schools | OR | 95% CI | *P* Value | LR $\chi^2$ | LR *P* Value |
|---|---|---|---|---|---|---|---|---|
| M2 progression | 2021-2024 | 27,778 | 157 | 1.034 | 0.991-1.079 | .126 | 2.34 | .126 |
| M3 progression | 2021-2023 | 16,642 | 156 | 1.036 | 1.000-1.073 | .048 | 3.89 | .049 |
| M4 progression | 2021-2022 | 7,660 | 154 | 1.039 | 1.003-1.077 | .035 | 4.43 | .035 |

**Note:** Odds ratios (ORs) and 95% CIs are from multilevel logistic regression models with institution-specific random intercepts. Models included PREview score, MCAT score, undergraduate grade point average (uGPA), age at matriculation, gender, underrepresented-in-medicine (URIM) status, parental educational attainment, and matriculation cohort. Analyses were restricted to earlier matriculation cohorts with longer follow-up for each progression milestone. Odds ratios represent the estimated change in outcome odds associated with a 1-point increase in PREview score after adjustment for the other covariates. LR $\chi^2$ values compare nested models estimated with and without PREview score.

**Table S3. Restricted Cubic Spline Sensitivity Analysis for PREview Score**

| Outcome | Nonlinearity $\chi^2$ | df | *P* Value |
| --- | --- | --- | --- |
| M2 progression | 5.79 | 2 | .055 |
| M3 progression | 1.79 | 2 | .408 |
| M4 progression | 1.25 | 2 | .536 |
| 4-year graduation | 0.07 | 2 | .968 |

**Note:** Restricted cubic spline models used 4 knots and included the same covariates and institution-specific random intercepts as the primary multilevel models. Joint Wald tests evaluated the nonlinear spline terms. There was no statistically significant evidence of departure from linearity for any primary outcome (all $P \geq .055$).

**Table S4. Multiplicity Sensitivity Analysis for Primary Outcomes**

| Outcome | Unadjusted *P* Value | Bonferroni-Adjusted *P* Value | Holm-Adjusted *P* Value | Benjamini-Hochberg-Adjusted *P* Value |
| --- | --- | --- | --- | --- |
| M2 progression | .0602 | .2410 | .0602 | .0602 |
| M3 progression | .0056 | .0225 | .0225 | .0116 |
| M4 progression | .0248 | .0991 | .0495 | .0330 |
| 4-year graduation | .0058 | .0232 | .0225 | .0116 |

**Note:** Unadjusted *P* values are 2-sided Wald *P* values for the PREview score coefficient in the primary multilevel logistic regression models. Adjusted *P* values account for the 4 primary outcomes using Bonferroni, Holm, and Benjamini-Hochberg procedures.
